# Maternal anxiety and depression symptoms, early childhood development in Bangladesh: a cross-sectional analysis of the 2025 Multiple Indicator Cluster Survey

**DOI:** 10.64898/2026.12.22.26371254

**Authors:** Mohammad Khalid Hasan, Maha Sultana Jabin, Saad Mohammad Quaish, Md Ashifur Rahman, Mohammod Jobayer Chisti, Tahmeed Ahmed, Haimainti Saha

**Author notes:** Corresponding author: Dr Mohammad Khalid Hasan, MBBS, MPH, Dhaka Hospital, icddr,b, Dhaka, Bangladesh.

## Abstract

**Background:** Maternal anxiety and depression are common in low- and middle-income countries. But nationally representative evidence on their associations with early childhood development, child socio-emotional difficulties and parenting practices remains limited. We examined these associations among children aged 24-59 months in Bangladesh.

**Methods:** We analysed data from 13,574 mother-child pairs included in the nationally representative Bangladesh Multiple Indicator Cluster Survey (MICS) 2025. Maternal anxiety and depressive symptoms were assessed with the Washington Group affect questions on the frequency and intensity of feeling worried, nervous or anxious and of feeling depressed. Responses were combined into four levels following the Washington Group analytic guidelines, and high symptoms were defined as level 3 or 4 on either domain. The outcomes included being developmentally on track according to the Early Childhood Development Index 2030 (ECDI2030), mother-reported child sadness and aggression, and violent discipline in the preceding month. Associations were examined using survey-weighted multivariable logistic regression, adjusting for child age and sex, maternal age, education, parity and other functional difficulty, household wealth quintile, residence, division, religion, the presence of two or more children under five, and whether the father lived in the household.

**Results:** Overall, 6.3% of mothers had high symptoms, that is level 3 or 4 on anxiety, on depression or on both (anxiety 4.9%, depression 3.8%, both 2.4%). High maternal symptoms were associated with lower odds of children being developmentally on track before adjustment (OR 0.77, 95% CI 0.65-0.90); after adjustment for potential confounders the association weaken (aOR 0.91, 95% CI 0.76-1.09). High maternal symptoms were associated with higher odds of mother-reported child sadness (aOR 2.54, 95% CI 1.88-3.44) and aggression (aOR 1.70, 95% CI 1.37-2.10). High maternal symptoms are also associated with any violent discipline (aOR 1.39, 95% CI 1.02-1.89) and severe physical punishment (aOR 1.48, 95% CI 1.23-1.77) to their child.

**Conclusion:** High maternal symptoms were associated with greater child socio-emotional difficulties and exposure to violent discipline while the lower odds of being developmentally on track seen before adjustment were largely accounted for by socioeconomic and family characteristics, leaving an adjusted estimate too imprecise to confirm or exclude a remaining association. longitudinal studies with independent assessment of children are needed to establish the direction of these associations.

## Introduction

Anxiety and depression are common among mothers in low- and middle-income countries (LMICs). A systematic review of studies from low- and lower-middle-income countries estimated a pooled prevalence of common mental disorders of 15.6% in pregnancy and 19.8% after birth.^1^ Symptoms often continue into the early years, when children develop the language, cognitive and socio-emotional skills that shape later learning and health.^2^

Maternal mental disorders are associated with poorer cognitive, language and socio-emotional outcomes in children.^2^ A meta-analysis found that maternal depression was associated with both internalising and externalising problems in offspring.^3^ Maternal depression has also been associated with less favourable parenting behaviours, including greater hostility and coercion and lower levels of positive engagement with children.^4^ The Nurturing Care Framework identifies responsive caregiving, opportunities for early learning, and safety and security as essential components of early childhood development, highlighting the importance of caregivers in fostering these conditions.^5^

Evidence from LMIC populations is limited and it rarely separates maternal symptoms from the socioeconomic disadvantage that accompanies them. In Indonesia’s national health survey, maternal depression was associated with higher odds of developmental delay among children aged 36 to 59 months (OR 1.9, 95% CI 1.6 to 2.2),^6^ whereas another analysis of the same survey found an association only when both parents were depressed.^7^ Among caregivers in rural China, depressive symptoms were linked to psychological aggression but not to overall violent discipline.^8^ In Bangladesh, a cohort in rural Sylhet found that persistent postpartum depressive symptoms were associated with lower cognitive and language scores at 24 months,^9^ and violent discipline is widespread, affecting 86% of children.^10^ Few studies have examined maternal symptoms, child development and the parenting children receive in the same mother-child pairs.

There is no nationally representative evidence from Bangladesh that relates maternal anxiety and depression to child development, socio-emotional difficulties and violent discipline in the same population while accounting for the socioeconomic and family circumstances that accompany maternal distress. We aimed to examine the associations of maternal anxiety and depressive symptoms with early childhood development, child socio-emotional difficulties and violent discipline among children aged 24-59 months in Bangladesh. We used data from the Bangladesh Multiple Indicator Cluster Survey (MICS) 2025, to measure maternal anxiety and depression symptoms assessed using the Washington Group affect questions, alongside the Early Childhood Development Index 2030 (ECDI2030), aligned with Sustainable Development Goal indicator 4.2.1, and a module on child discipline.^11,12^

## Methods

### Study design and data source

We conducted a secondary analysis of the Bangladesh Multiple Indicator Cluster Survey (MICS) 2025, the seventh round of MICS in Bangladesh. The survey was implemented by the Bangladesh Bureau of Statistics (BBS) with technical support from UNICEF.^13^ Fieldwork took place from February to June 2025. We report the study following the STROBE guideline for cross-sectional studies.^14^

MICS 2025 used a two-stage stratified cluster sample designed to give nationally representative estimates for urban and rural areas and for each division. In the first stage, 3,149 enumeration areas (clusters) were selected within 131 explicit strata with probability proportional to size. In the second stage, 20 households were selected systematically in each cluster. Of 62,980 sampled households, 61,207 completed the household interview (97.9% of 62,519 occupied households). All women aged 15-49 years in selected households were eligible for the women’s questionnaire (64,405 of 67,246 completed; 95.8%). The mother or primary caretaker of each child under five completed the under-five questionnaire (23,357 of 24,680 children; 94.6%).

### Study population

We linked the under-five file to the women’s file using the cluster, household and mother’s line numbers. We included children aged 24-59 months, the age range of the ECDI2030 module, whose biological mother was the respondent and had completed the women’s interview. The anxiety and depression questions were asked only of women aged 18-49 years, so children of mothers aged 15-17 years were excluded. Fig. 1 shows the selection of the analytic sample.

**Fig. 1.**
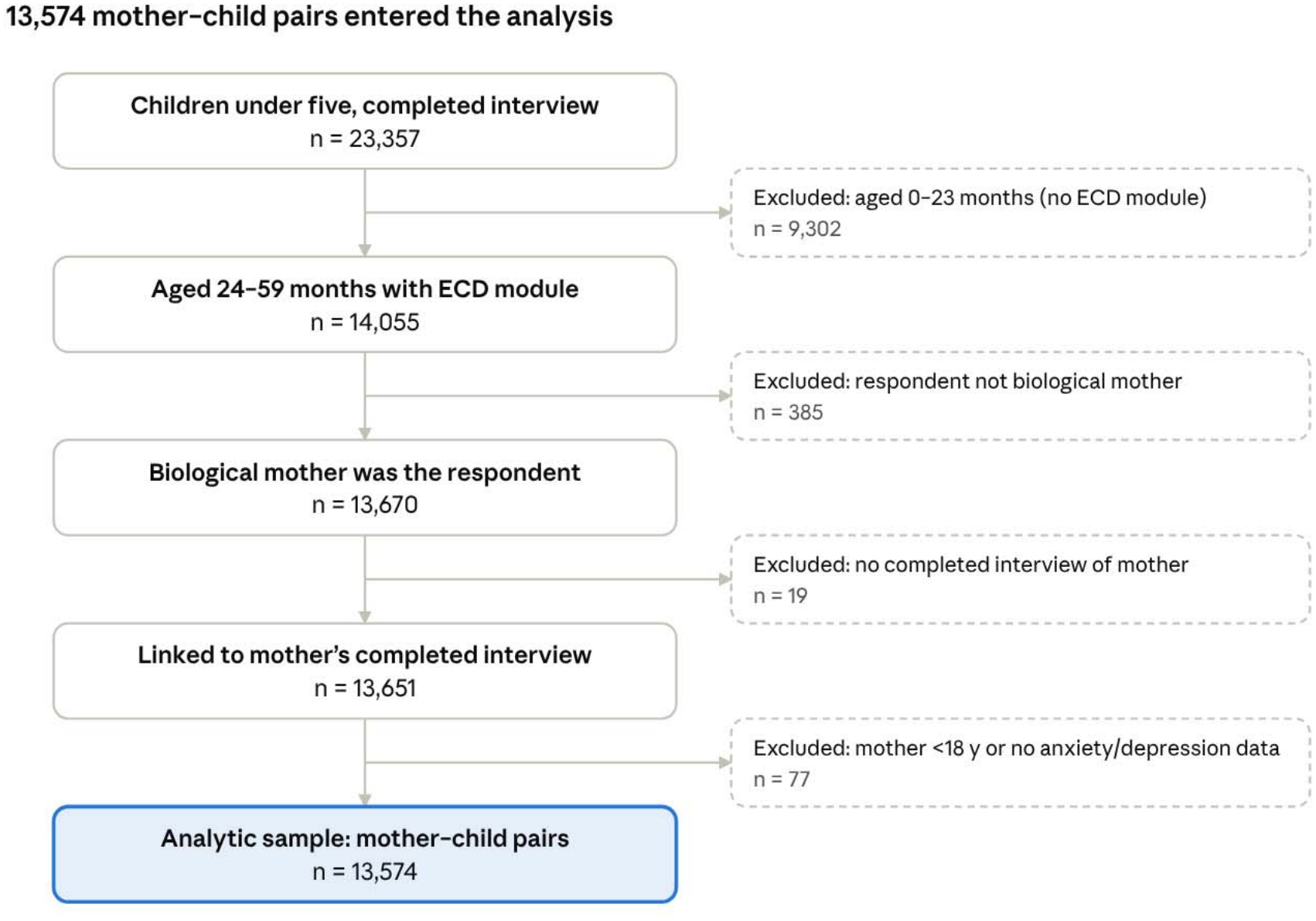
Selection of the analytic sample of mother-child pairs, Bangladesh Multiple Indicator Cluster Survey 2025. ECD, early childhood development Participant flow, Bangladesh MICS 2025 children’s and women’s files Most exclusions were children too young for the ECD module; 96.6% of eligible children aged 24-59 months entered the analysis.

**Figure 2.**
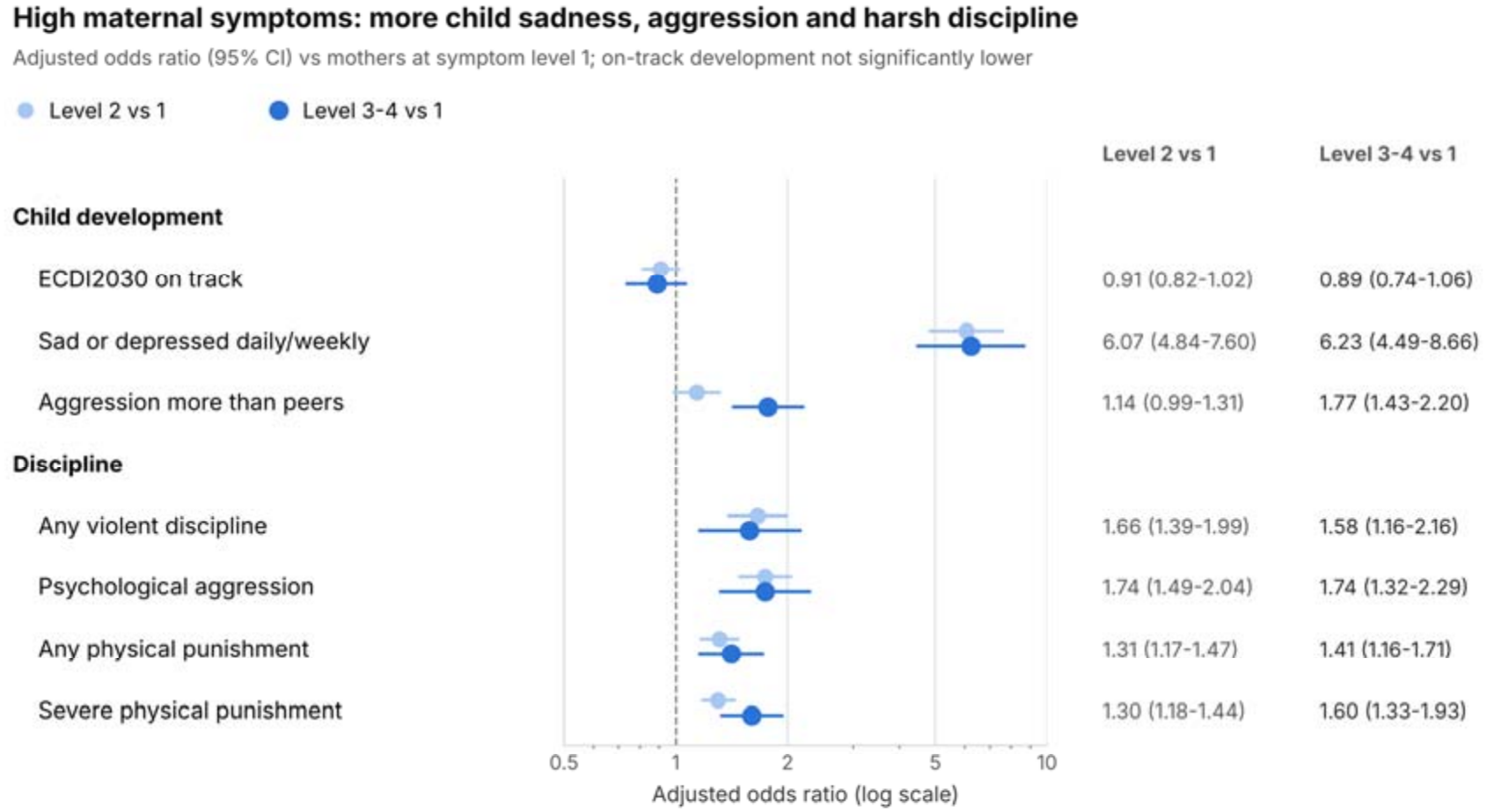
· Adjusted ORs from Table 3 · survey-weighted logistic regression, n = 13,572

### Exposure: maternal anxiety and depression symptoms

Maternal symptoms were measured with the affect questions of the Washington Group Short Set on Functioning-Enhanced, administered in the adult functioning module. Women were asked how often they felt worried, nervous or anxious and how often they felt depressed (daily, weekly, monthly, a few times a year, never). Those reporting the feeling at any frequency were asked how intense it was the last time (a little, a lot, or somewhere in between).

Following the Washington Group analytic guidelines,^15^ we combined the frequency and intensity responses into four levels, separately for anxiety and for depression. Level 1 was feelings reported a few times a year or never. Level 2 was feelings reported monthly (at any intensity), daily or weekly with a little intensity, or weekly with an intensity between a little and a lot. Level 3 was feelings reported daily with an intensity between a little and a lot, or weekly with a lot of intensity. Level 4 was feelings reported daily with a lot of intensity. These four levels reproduce the Washington Group classification exactly; the full frequency-by-intensity grid is shown in Supplementary Table S1. The guidelines keep anxiety and depression as separate indicators and do not specify a combined measure. We therefore assigned each mother the higher of her two levels, so that a mother at level 3 for anxiety and level 2 for depression was classified at level 3.

This was decided before analysis, because the two domains were strongly correlated in our data (Spearman rho 0.68) and overlapped substantially (2.4% of mothers were at level 3 or 4 on both, 2.5% on anxiety only and 1.3% on depression only), and because a single exposure avoided splitting an already small high-symptom group across two correlated variables. Because this exposure does not distinguish the two domains, we refer throughout to high maternal symptoms, meaning high symptoms of anxiety, of depression, or of both, and report anxiety and depression as separate exposures for every outcome in Supplementary Table S2. The primary exposure was high symptoms, defined as level 3 or 4 on either anxiety or depression, compared with levels 1 or 2. Levels 3 and 4 were grouped because both describe symptoms occurring at least weekly at substantial intensity, and because level 4 alone applied to only 2.4% of mothers (360 of 13,574), too few for the less common outcomes. To assess whether the associations became stronger as symptoms became more severe (a dose-response pattern), we also compared level 2 and levels 3-4 separately with level 1, and tested for a linear trend across these three ordered categories. Level 4 alone is the cut-off that the Washington Group uses to identify disability in these domains, so in a pre-specified sensitivity analysis only mothers at level 4 were classified as having high symptoms and were compared with mothers at levels 1-3.

### Outcomes

*Early childhood development:* The primary outcome was whether the child was developmentally on track on the Early Childhood Development Index 2030 (ECDI2030), the measure used for Sustainable Development Goal indicator 4.2.1.^11,12^ Mothers answered 20 questions about milestones in health, learning and psychosocial well-being. We scored the items with the official UNICEF ECDI2030 Stata syntax (December 2021 version).^16^ For the 18 yes/no items, a milestone was counted as achieved if the mother answered “yes”, and as not achieved if she answered “no” or “don’t know” or gave no answer. The two psychosocial items ask about problems rather than skills, so they are scored differently: the milestone was counted as not achieved only if the child seemed very sad or depressed every day, or kicked, bit or hit other children more or a lot more than children of the same age, or if the answer was missing. All other answers, including “don’t know”, were counted as achieved. A child was classified as developmentally on track if the total number of milestones achieved reached the threshold for the child’s age: at least 7 at 24-29 months, 9 at 30-35 months, 11 at 36-41 months, 13 at 42-47 months and 15 at 48-59 months.^11^ Using this method, 71.4% of all children aged 24-59 months in our data were on track (weighted national estimate), compared with 70.9% published by UNICEF Bangladesh.^13^

*Socio-emotional difficulties:* As secondary outcomes, we analysed the two psychosocial items separately, each as a yes/no indicator of a reported difficulty: the child seeming very sad or depressed daily or weekly, and the child kicking, biting or hitting other children more or a lot more than children of the same age. The sadness indicator therefore used a wider definition (daily or weekly) than the ECDI2030 scoring (daily only). Children whose mothers answered “don’t know” or gave no answer were excluded from the analysis of that item.

*Violent discipline:* Discipline was measured with the MICS child discipline module, which asks whether any household member used specific methods to discipline the child in the past month. From these items we defined four indicators: (1) psychological aggression: shouting, yelling or screaming at the child, or calling the child dumb, lazy or another such name; (2) physical punishment: shaking the child; spanking, hitting or slapping the child on the bottom with a bare hand; hitting the child on the bottom or elsewhere with a belt, hairbrush, stick or other hard object; hitting the child on the face, head or ears; hitting the child on the hand, arm or leg; or beating the child over and over as hard as one could; (3) severe physical punishment: hitting the child on the face, head or ears, or beating the child over and over as hard as one could; and (4) any violent discipline: psychological aggression, physical punishment, or both.

### Operational definitions

*Maternal symptom level:* The higher of the mother’s Washington Group anxiety and depression levels (1 to 4).

*High maternal symptoms:* Level 3 or 4 on either anxiety or depression (primary exposure).

*Low maternal symptoms:* Level 1 or 2 on both anxiety and depression (reference group for the primary comparison).

*Symptom levels for dose-response:* Level 1 (reference), level 2, and levels 3-4.

*Washington Group disability cut-off:* Level 4 on either anxiety or depression, used to define high symptoms in the sensitivity analysis.

*Developmentally on track:* A number of ECDI2030 milestones achieved at or above the age-specific threshold: 7 at 24-29 months, 9 at 30-35 months, 11 at 36-41 months, 13 at 42-47 months and 15 at 48-59 months.

*Frequent sadness:* The child seeming very sad or depressed daily or weekly.

*Aggression:* The child kicking, biting or hitting other children more or a lot more than children of the same age.

*Psychological aggression:* Shouting, yelling or screaming at the child, or calling the child dumb, lazy or another such name, by any household member in the past month.

*Physical punishment:* Shaking the child; spanking, hitting or slapping the child on the bottom with a bare hand; hitting the child on the bottom or elsewhere with a belt, hairbrush, stick or other hard object; hitting the child on the face, head or ears; hitting the child on the hand, arm or leg; or beating the child over and over as hard as one could, by any household member in the past month.

*Severe physical punishment:* Hitting the child on the face, head or ears, or beating the child over and over as hard as one could.

*Any violent discipline:* Psychological aggression, physical punishment, or both.

### Covariates

Covariates were chosen a priori as plausible common causes of maternal mental health and child outcomes. Child characteristics were age group (24-35, 36-47, 48-59 months) and sex. Maternal characteristics were age group (18-24, 25-34, 35-49 years), education (none or primary, lower secondary or secondary, higher secondary or above), number of children ever born, and any other functional difficulty. Other functional difficulty was defined as a lot of difficulty, or inability, in seeing, hearing, walking, remembering or concentrating, self-care, communicating, lifting, or fine motor tasks. Household characteristics were the MICS wealth index quintile, urban or rural residence, division, religion of the household head, two or more children under five in the household, and whether the child’s father lived in the household.

### Statistical analysis

Data were analysed using Stata version 16.0 (StataCorp LLC, College Station, TX, USA). All analyses accounted for the complex survey design using the under-five sampling weights, clusters as primary sampling units, and strata. Variances were estimated by Taylor series linearisation. Analyses of the study population were run as subpopulation (domain) analyses that retained the full sample design. Confidence intervals used t-distribution degrees of freedom equal to the number of clusters minus the number of strata.

We described the sample by maternal symptom status using unweighted counts and weighted percentages and compared groups with design-based Wald tests. We estimated weighted prevalence of each outcome by symptom level. Survey-weighted logistic regression gave crude and adjusted odds ratios (aOR) with 95% confidence intervals for high versus low symptoms, and for levels 2 and 3-4 versus level 1. A test for trend entered symptom level as a continuous term. To understand the attenuation of the on-track association after adjustment, we examined, in a post hoc check, how the estimate changed when each group of covariates was added alone to the crude model and removed alone from the fully adjusted model.

As an exploratory, non-causal decomposition, we estimated how much of the associations with socio-emotional difficulties was statistically accounted for by violent discipline, using the difference method.^17^ We estimated the adjusted average marginal risk difference for high versus low symptoms from models without (total effect) and with (direct effect) the mediator; the indirect effect was their difference. Confidence intervals for the indirect effect and the proportion mediated came from 200 bootstrap replicates that resampled clusters within strata. Mediation was not estimated for ECDI2030 on-track status because its adjusted total association was compatible with no difference.

Sensitivity analyses used the Washington Group level 4 cut-off as the exposure; added child stunting (height-for-age z-score below -2 SD, WHO standards) and having three or more children’s books; and excluded children with functional difficulties or mothers with other functional difficulties. We repeated the primary analysis with a stricter scoring of the two psychosocial items, in which sadness daily or weekly and “don’t know” on either item were scored as not achieved. Because the two psychosocial items form part of the ECDI2030 and are also secondary outcomes, we analysed the number of milestones achieved on the 18 non-psychosocial items as a continuous outcome with linear regression. We tested effect modification by child sex and household poverty (poorest two quintiles) with interaction terms. Covariate data were missing for 2 children (<0.1%). “Don’t know” responses excluded 400 children (2.9%) from the sadness analysis and 178 (1.3%) from the aggression analysis, and height-for-age was unavailable for 599 (4.4%) in the sensitivity analysis that added stunting. Given these small proportions we used complete-case analysis, which assumes that missingness is unrelated to the outcome after adjustment for covariates. Modelling parity as categorical rather than linear did not change the main estimate (aOR 0.91, 0.76-1.08), and every model had at least 25 outcome events per parameter. The analysis plan was defined before modelling but was not registered or published. The decomposition analyses for socio-emotional outcomes and the test for trend were added after the initial results and are exploratory. The initial analysis scored the two psychosocial items by our reading of the questionnaire; this was corrected to the official UNICEF syntax before submission, and results under the initial scoring are reported as a sensitivity analysis. No adjustment was made for multiple comparisons, so secondary outcomes should be regarded as hypothesis-generating. A two-sided P<0.05 was considered statistically significant.

### Ethics

This study was a secondary analysis of anonymised data obtained from the UNICEF MICS programme after registration and approval of the research objectives; no identifiable information was available to the authors, and further ethics review was therefore not required. The original survey protocol was approved by the icddr,b Ethical Review Committee (PR-24113). Informed consent was obtained from all adult respondents, and consent from a parent or caretaker plus assent were obtained for respondents under 18 years.^13^

## Results

The analytic sample comprised 13,574 mother-child pairs. Overall, 6.3% of mothers had high maternal symptoms (Washington Group levels 3-4), while 25.5% were classified at level 2. The weighted prevalence of high anxiety symptoms was 4.9% (95% CI 4.5-5.4), and that of high depression symptoms was 3.8% (95% CI 3.4-4.2). Overall, 2.4% (95% CI 2.1-2.8) met the level 4 disability cut-off.

Maternal symptom level varied significantly across several sociodemographic characteristics (Table 1). Compared with mothers reporting low symptoms, those with high symptoms were more likely to be aged 35-49 years (20.9% vs 17.3%), to have no education or only primary education (31.3% vs 23.6%), and to belong to the two poorest wealth quintiles. They were less likely to have completed higher secondary education or above (15.4% vs 22.7%) or to live in the richest wealth quintile (11.6% vs 19.8%). High symptoms were also more prevalent among mothers living in rural areas and among those in Muslim-headed households. The proportion living with the child’s father was lower among mothers with high symptoms than among those with low symptoms (75.4% vs 85.3%). Other functional difficulties were substantially more common among mothers with high symptoms (8.7% vs 1.1%). Maternal symptom level also varied across administrative divisions (all relevant design-based tests, p<0.05). Child age, child sex and the presence of two or more children under five in the household did not differ significantly by maternal symptom category.

**Table 1.** Characteristics of mother-child pairs by maternal symptom level.

| Characteristic | All, n (%) | Low symptoms (level 1-2), n (%) | High symptoms (level 3-4), n (%) | P |
|---|---|---|---|---|
| Total | 13,574 (100) | 12,660 (93.7) | 914 (6.3) |  |
| **Child age (months)** |  |  |  | 0.160 |
| 24-35 | 4,741 (35.3) | 4,460 (35.5) | 281 (31.9) |  |
| 36-47 | 4,513 (33.0) | 4,190 (32.9) | 323 (34.3) |  |
| 48-59 | 4,320 (31.7) | 4,010 (31.5) | 310 (33.8) |  |
| Child sex |  |  |  | 0.193 |
| Female | 6,556 (48.2) | 6,124 (48.4) | 432 (45.8) |  |
| **Maternal age (years)** |  |  |  | <0.001 |
| 18-24 | 4,308 (31.8) | 4,074 (32.3) | 234 (25.0) |  |
| 25-34 | 6,879 (50.7) | 6,391 (50.5) | 488 (54.1) |  |
| 35-49 | 2,387 (17.5) | 2,195 (17.3) | 192 (20.9) |  |
| **Maternal education** |  |  |  | <0.001 |
| None or primary | 3,356 (24.1) | 3,072 (23.6) | 284 (31.3) |  |
| Lower secondary or secondary | 7,244 (53.6) | 6,758 (53.7) | 486 (53.3) |  |
| Higher secondary or above | 2,972 (22.2) | 2,828 (22.7) | 144 (15.4) |  |
| **Wealth quintile** |  |  |  | <0.001 |
| Poorest | 3,213 (20.3) | 2,954 (20.0) | 259 (25.0) |  |
| Second | 2,929 (20.1) | 2,692 (19.8) | 237 (25.3) |  |
| Middle | 2,681 (19.9) | 2,494 (19.8) | 187 (21.3) |  |
| Fourth | 2,537 (20.4) | 2,397 (20.7) | 140 (16.8) |  |
| Richest | 2,214 (19.2) | 2,123 (19.8) | 91 (11.6) |  |
| **Residence (Urban)** | 3,694 (29.2) | 3,472 (29.5) | 222 (24.9) | 0.035 |
| **Religion of household head (Muslim)** | 12,324 (92.5) | 11,464 (92.4) | 860 (94.7) | 0.039 |
| **Two or more under-five children in household (Yes)** | 3,440 (25.7) | 3,215 (25.6) | 225 (26.7) | 0.599 |
| **Father lives in household (Yes)** | 11,634 (84.7) | 10,926 (85.3) | 708 (75.4) | <0.001 |
| **Mother has other functional difficulty (Yes)** | 234 (1.6) | 161 (1.1) | 73 (8.7) | <0.001 |
| **Division** |  |  |  | <0.001 |
| Barishal | 1,145 (5.4) | 1,061 (5.3) | 84 (6.0) |  |
| Chattogram | 3,007 (23.6) | 2,853 (23.7) | 154 (22.3) |  |
| Dhaka | 2,853 (23.8) | 2,716 (24.5) | 137 (12.9) |  |
| Khulna | 1,788 (10.2) | 1,652 (10.2) | 136 (10.9) |  |
| Mymensingh | 833 (8.5) | 744 (8.3) | 89 (11.2) |  |
| Rajshahi | 1,331 (11.3) | 1,203 (10.9) | 128 (17.9) |  |
| Rangpur | 1,657 (10.8) | 1,588 (11.1) | 69 (7.0) |  |
| Sylhet | 960 (6.4) | 843 (6.1) | 117 (11.8) |  |

n = unweighted count; % = survey-weighted column percentage. p = design-based Wald test (survey logistic regression of high symptoms on the characteristic). Symptom levels follow the Washington Group Short Set Enhanced scoring of anxiety and depression frequency and intensity; high = level 3 or 4 on either. Other functional difficulty = a lot of difficulty or cannot do in seeing, hearing, walking, remembering, self-care, communicating, lifting or fine motor domains.

Overall, 71.7% (95% CI 70.8-72.6) of children were developmentally on track according to the ECDI2030 (Table 2). The weighted prevalence of on-track development decreased across maternal symptom categories, from 73.0% (95% CI 71.9-74.0) among children of mothers at level 1 to 69.7% (95% CI 67.8-71.6) at level 2 and 66.4% (95% CI 62.9-69.9) at levels 3-4.

**Table 2.** Weighted prevalence of child development and parenting outcomes by maternal symptom level.

| Outcome | All, % (95% CI) | Level 1, % (95% CI) | Level 2, % (95% CI) | Level 3-4, % (95% CI) |
|---|---|---|---|---|
| Child development |  |  |  |  |
| ECDI2030 developmentally on track | 71.7 (70.8-72.6) | 73.0 (71.9-74.0) | 69.7 (67.8-71.6) | 66.4 (62.9-69.9) |
| Seems very sad or depressed daily or weekly | 4.9 (4.4-5.3) | 1.9 (1.6-2.2) | 11.2 (9.8-12.6) | 10.8 (8.2-13.3) |
| Kicks, bites or hits more than peers | 11.8 (11.2-12.5) | 10.8 (10.0-11.5) | 12.6 (11.4-13.9) | 19.4 (16.4-22.5) |
| Discipline (past month) |  |  |  |  |
| Any violent discipline | 90.9 (90.3-91.5) | 89.7 (89.0-90.5) | 93.4 (92.5-94.4) | 93.2 (91.4-95.0) |
| Psychological aggression | 87.8 (87.2-88.5) | 86.2 (85.3-87.0) | 91.5 (90.4-92.5) | 91.5 (89.5-93.5) |
| Any physical punishment | 74.5 (73.6-75.4) | 73.0 (71.8-74.1) | 77.5 (75.8-79.1) | 78.9 (76.0-81.8) |
| Severe physical punishment | 31.2 (30.3-32.2) | 29.2 (28.0-30.3) | 34.4 (32.6-36.2) | 40.8 (36.8-44.8) |

Unweighted n: all 13,574; level 1, 9,106; level 2, 3,554; level 3-4, 914. Percentages weighted with the children's sample weight; 95% CIs by Taylor linearisation accounting for strata and clusters. Sadness and aggression exclude “don't know” responses (n=13,172 and 13,394). Violent discipline: psychological aggression (shouting, yelling or screaming; calling the child dumb or lazy) or physical punishment (shaking; spanking with a bare hand; hitting with an object; hitting the face, head or ears; hitting the hand, arm or leg; beating as hard as one could). Severe = hitting the face, head or ears, or beating as hard as one could.

Reported socio-emotional difficulties were more common among children whose mothers were at level 2 or above, although the two items differed in pattern. The prevalence of children reported to seem very sad or depressed daily or weekly rose from 1.9% among those whose mothers were at level 1 to 11.2% at level 2, and was 10.8% at levels 3-4, so almost all of the difference lay between level 1 and level 2 rather than across the full range of symptom levels. The prevalence of aggression, defined as kicking, biting or hitting more than other children, rose across the three categories, from 10.8% at level 1 to 12.6% at level 2 and 19.4% at levels 3-4.

Violent discipline was common across all maternal symptom categories, affecting 90.9% of children overall. Its prevalence was 89.7% among children of mothers at level 1 and approximately 93% among those at levels 2 and 3-4. Psychological aggression and any physical punishment were also common. Severe physical punishment showed a clearer gradient, increasing from 29.2% at level 1 to 34.4% at level 2 and 40.8% at levels 3-4.

In crude analysis (Table 3), high maternal symptoms were associated with lower odds of children being developmentally on track (OR 0.77, 95% CI 0.65-0.90). The estimate moved towards the null after adjustment for child, maternal and household characteristics, and the adjusted interval included no difference (aOR 0.91, 95% CI 0.76-1.09). The adjusted odds of being on track decreased across symptom levels (aOR per symptom-level increase 0.93, 95% CI 0.86-1.00; p=0.063). The full adjusted model is shown in Supplementary Table S5.

**Table 3.** Associations of maternal symptom level with child development and parenting outcomes.

| **Outcome** | **High vs low symptoms: crude OR (95% CI)** | **High vs low symptoms: aOR (95% CI)** | **Level 2 vs 1: aOR (95% CI)** | **Level 3-4 vs 1: aOR (95% CI)** | **P value** |
|---|---|---|---|---|---|
| **Child development (ECDI2030 on track)** | 0.77 (0.65-0.90) | 0.91 (0.76-1.09) | 0.91 (0.82-1.02) | 0.89 (0.74-1.06) | 0.063 |
| **Sad or depressed daily/weekly** | 2.59 (1.95-3.43) | 2.54 (1.88-3.44) | 6.07 (4.84-7.60) | 6.23 (4.49-8.66) | <0.001 |
| **Aggression more than peers** | 1.89 (1.53-2.33) | 1.70 (1.37-2.10) | 1.14 (0.99-1.31) | 1.77 (1.43-2.20) | <0.001 |
| **Discipline** |  |  |  |  |  |
| Any violent discipline | 1.39 (1.04-1.86) | 1.39 (1.02-1.89) | 1.66 (1.39-1.99) | 1.58 (1.16-2.16) | <0.001 |
| Psychological aggression | 1.52 (1.17-1.98) | 1.50 (1.15-1.97) | 1.74 (1.49-2.04) | 1.74 (1.32-2.29) | <0.001 |
| Any physical punishment | 1.30 (1.09-1.56) | 1.30 (1.08-1.57) | 1.31 (1.17-1.47) | 1.41 (1.16-1.71) | <0.001 |
| Severe physical punishment | 1.56 (1.32-1.85) | 1.48 (1.23-1.77) | 1.30 (1.18-1.44) | 1.60 (1.33-1.93) | <0.001 |

Adjusted for child age group and sex; maternal age group, education, other functional difficulty and number of children ever born; household wealth quintile, urban residence, division, religion, two or more under-five children and father living in the household.

The associations with child socio-emotional difficulties persisted after adjustment. Children of mothers with high symptoms had higher odds of being reported as sad or depressed daily or weekly (aOR 2.54, 95% CI 1.88-3.44) and of displaying aggression more frequently than their peers (aOR 1.70, 95% CI 1.37-2.10). Compared with level 1, the adjusted odds of frequent sadness were markedly elevated at level 2 (aOR 6.07, 95% CI 4.84-7.60) and levels 3-4 (aOR 6.23, 95% CI 4.49-8.66). Because the reference group for the primary comparison combined levels 1 and 2, the primary estimate for sadness (aOR 2.54) is smaller than either of these estimates relative to level 1 alone. For aggression, the association was more pronounced at levels 3-4 (aOR 1.77, 95% CI 1.43-2.20), whereas the estimate for level 2 was smaller and not statistically significant (aOR 1.14, 95% CI 0.99-1.31). Trends across symptom levels were statistically significant for both socio-emotional outcomes (p<0.001).

High maternal symptoms were also associated with greater odds of reported violent discipline. After adjustment, the odds were higher for any violent discipline (aOR 1.39, 95% CI 1.02-1.89), psychological aggression (aOR 1.50, 95% CI 1.15-1.97), any physical punishment (aOR 1.30, 95% CI 1.08-1.57) and severe physical punishment (aOR 1.48, 95% CI 1.23-1.77). The adjusted trends across symptom levels were statistically significant for all four discipline outcomes (p<0.001).

When anxiety and depression were examined separately, associations were in the same direction and broadly similar in magnitude for every outcome (Supplementary Table S2). Depression symptoms showed a stronger association with frequent child sadness (aOR 3.57, 95% CI 2.54-5.02) than anxiety symptoms (aOR 2.07, 95% CI 1.48-2.89), although the confidence intervals overlapped. Both were associated with higher odds of aggression (depression aOR 1.89, 95% CI 1.47-2.43; anxiety aOR 1.64, 95% CI 1.30-2.07), psychological aggression and severe physical punishment. Neither was significantly associated with ECDI2030 on-track status, and neither reached significance for any violent discipline when examined alone (depression aOR 1.36, 95% CI 0.93-1.97; anxiety aOR 1.34, 95% CI 0.95-1.88).

In the exploratory decomposition analysis, severe physical punishment accounted statistically for 10.7% (95% CI 4.3-21.4) of the higher probability of aggression among children of mothers with high symptoms and 4.0% (95% CI 1.3-7.6) of the higher probability of frequent sadness or depression (Supplementary Table S6). When any violent discipline was considered instead, the proportion accounted for was 3.6% (95% CI 0.3-7.8) for aggression and -1.0% (95% CI -3.2 to 0.3) for sadness. These estimates represent statistical decomposition of cross-sectional associations and do not establish causal mediation.

### Sensitivity analyses and effect modification

The main findings were generally consistent across the sensitivity analyses (Supplementary Table S3). Using the level 4 cut-off to define high maternal symptoms produced similar associations with on-track development (aOR 0.89, 95% CI 0.66-1.20), frequent sadness (aOR 2.86, 95% CI 1.81-4.52) and aggression (aOR 1.79, 95% CI 1.28-2.50). At this stricter cut-off the associations with severe physical punishment (aOR 1.76, 95% CI 1.31-2.35) and any physical punishment (aOR 1.47, 95% CI 1.09-1.99) persisted, whereas the intervals for any violent discipline (aOR 1.40, 95% CI 0.86-2.30) and psychological aggression (aOR 1.52, 95% CI 0.99-2.32) included no difference, in keeping with the smaller number of mothers at level 4 (Supplementary Table S2). Estimates were also similar after additionally adjusting for child stunting and the presence of at least three children’s books, and after excluding children or mothers with other functional difficulties.

Applying stricter scoring to the two ECDI2030 psychosocial items yielded a similar estimate for on-track development (aOR 0.90, 95% CI 0.76-1.08). When the ECDI2030 score was calculated using only the 18 non-psychosocial items, there was no clear association with the number of milestones achieved (β -0.12, 95% CI -0.37 to 0.12). The estimate for the total 20-item score was also not statistically significant (β -0.22, 95% CI -0.47 to 0.04).

There was no evidence that the association between maternal symptoms and ECDI2030 on-track status differed by child sex (ORs 1.08, 95% CI 0.76-1.54; p for interaction=0.67) or household poverty (ORs 0.95, 95% CI 0.67-1.33; p for interaction=0.75; Supplementary Table S4).

## Discussion

In this nationally representative sample from Bangladesh, high maternal symptoms were relatively uncommon but clustered with socioeconomic disadvantage and the absence of the child’s father from the household. Children of mothers with high symptoms were less likely to be developmentally on track in crude analyses; but the association attenuated after adjustment for sociodemographic and household characteristics. High maternal symptoms were associated with greater odds of children being reported as frequently sad or depressed and as more aggressive than their peers. They were also associated with higher odds of all forms of violent discipline, with the strongest association observed for severe physical punishment. Exploratory decomposition suggested that severe physical punishment accounted statistically for a modest proportion of the association with child aggression.

High maternal symptoms were concentrated among socioeconomically disadvantaged mothers. Mothers with high symptoms were more often in the two poorest wealth quintiles, more often had no or only primary education (31.3% compared with 23.6%), and less often lived with the child’s father (75.4% compared with 85.3%). This matches the systematic review of common perinatal mental disorders in low- and middle-income countries by Fisher and colleagues, in which poverty, low education and the absence of a supportive partner were the most consistent determinants. The same social conditions that generate maternal distress also constrain the care, stimulation and material resources a child receives.

The association between maternal symptoms and developmental status was substantially weakened once family circumstances were accounted for. The crude odds ratio of 0.77 (95% CI 0.65 to 0.90) moved to 0.91 (0.76 to 1.09) after adjustment, an interval compatible with anything from a 24% reduction to a 9% increase in the odds of being on track, so these data can neither establish nor rule out an association of the size reported elsewhere. The trend across symptom levels pointed in the same direction without reaching conventional significance (aOR per level 0.93, 0.86 to 1.00; P=0.063), and the continuous milestone count showed no clear difference.

This is weaker than several previous reports. In Indonesia’s national survey, maternal depression was associated with higher odds of delay on the Early Child Development Index among children aged 36 to 59 months (OR 1.9, 95% CI 1.6 to 2.2),^6^ although a second analysis of the same survey found an association only when both parents were depressed.^7^ Among kindergarten children in Beijing, maternal depression was associated with ECDI2030 delay with an odds ratio of 3.09 (1.77 to 5.40) after adjustment for sociodemographic characteristics.^18^ In rural Bangladesh, persistent postpartum depressive symptoms were associated with Bayley cognitive and language scores about 2 to 3 points lower at 24 months.^9^ Three differences plausibly account for the gap. The Beijing sample was a higher-income convenience sample in which 34% of mothers were depressed, so both the exposure contrast and the confounding structure differ from a national sample. The Bayley scales measure development continuously, whereas the ECDI2030 on-track indicator is a binary population-monitoring threshold that was never designed to detect differences of a few points.^11^ The Washington Group questions capture symptoms at the time of interview, while the strongest developmental evidence concerns perinatal and persistent depression.^2,9^

Children of mothers with high symptoms were more often reported as frequently sad (aOR 2.54, 95% CI 1.88 to 3.44) and as more aggressive than their peers (aOR 1.70, 1.37 to 2.10). The direction agrees with the meta-analysis by Goodman and colleagues, which linked maternal depression to both internalising and externalising problems in children.^3^ The two outcomes behaved differently across symptom levels, and the difference matters for how they should be read. Frequent sadness rose as a step: the adjusted odds were already 6.07 (4.84 to 7.60) at level 2 and did not rise further at levels 3 to 4 (6.23, 4.49 to 8.66). Aggression rose as a gradient, from 1.14 (0.99 to 1.31) at level 2 to 1.77 (1.43 to 2.20) at levels 3 to 4. Because mothers reported both their own symptoms and their children’s behaviour, a step at the lowest symptomatic level is what shared reporting would produce, since a mother who endorses any affective symptom may also read sadness into her child; Richters set out this problem for maternal reports of child behaviour.^19^

High maternal symptoms were associated with every form of violent discipline, most strongly with severe physical punishment (aOR 1.48, 95% CI 1.23 to 1.77; 40.8% compared with 29.2%). This is consistent with the meta-analysis by Lovejoy and colleagues, in which maternal depression was associated with more hostile and coercive parenting.^4^ It differs from the study of caregivers in rural China by Qiu and colleagues, who found depressive symptoms associated with psychological aggression but not with violent discipline overall.^8^ The likely reason is a ceiling: violent discipline reached 90.9% of children in this sample, so almost every mother is already above the threshold and there is little room for a difference to appear in the composite. The same ceiling explains why, when anxiety and depression were analysed separately, neither alone reached significance for any violent discipline (depression aOR 1.36, 0.93 to 1.97; anxiety aOR 1.34, 0.95 to 1.88) while both did for severe physical punishment. Severity, not occurrence, is what discriminates in a setting where violent discipline is near universal.

Harsher discipline accounted for only a small part of the association with children’s socio-emotional difficulties. In exploratory decomposition, severe physical punishment accounted statistically for 10.7% (95% CI 4.3 to 21.4) of the higher probability of aggression and 4.0% (1.3 to 7.6) of the higher probability of frequent sadness. The direction is expected, given the consistent association between physical punishment and child aggression in the meta-analysis by Gershoff and Grogan-Kaylor,^20^ but the share is smaller than the 18% that Zou and colleagues attributed to responsive caregiving in Beijing,^18^ which is a different and broader mediator measured in a different population. Because the design is cross-sectional, these proportions describe a statistical decomposition and not causal mediation, and the direction of the association between symptoms and discipline cannot be determined.

## Strengths and limitations

The principal strength of this study is that it brings maternal mental health, child development and parenting into a single nationally representative sample of mother-child pairs, which has not previously been possible for Bangladesh. The sample is large and probability-based, estimation accounted for the survey weights, strata and primary sampling units, and both of the central instruments are internationally standardised: the ECDI2030 scored with the official UNICEF syntax and the Washington Group affect questions scored by the published analytic guidelines. We examined symptom severity rather than a single dichotomy, analysed anxiety and depression both together and separately, and tested the main findings against a stricter exposure cut-off, additional confounders and the exclusion of mothers and children with other functional difficulties.

There is some limitation of this study. The design is cross-sectional, so temporal order cannot be established, and a mother may be distressed because her child is difficult as readily as the reverse. Mothers reported their own symptoms and all child and parenting outcomes, so shared-reporter bias is the main threat to the socio-emotional findings and, given the absence of a severity gradient, may account for a substantial part of the sadness association; the ECDI2030 milestones are more concrete and are probably less affected, though not immune. Residual confounding is likely, since paternal mental health, intimate partner violence and household conflict were not measured and each could generate both the exposure and the outcomes. The mothers aged 15 to 17 years were excluded because the affect questions were not administered to them, which removes the youngest and, in several respects, the most vulnerable mothers from the analysis.

## Implications

These findings highlight three priorities for policy and practice. First, the concentration of maternal symptoms among households experiencing poverty, lower educational attainment and father absence suggests that maternal mental health should be addressed within broader strategies to support disadvantaged families. Approaches that integrate mental health care with existing maternal, child health and social-support services may be particularly relevant.

Second, the associations between maternal symptoms, harsher discipline and children’s socio-emotional difficulties suggest that parenting programmes in Bangladesh could incorporate brief maternal mental health screening and appropriate support or referral. Such integration may help identify families in which maternal distress and challenging parenting circumstances coexist, while recognising that the cross-sectional associations observed here do not establish the direction of these relationships.

Third, task-shared approaches may offer a feasible means of extending support. A cognitive behavioural therapy-based programme delivered by community health workers in rural Pakistan reduced the proportion of mothers meeting criteria for major depression at six months from 53% to 23% (adjusted odds ratio 0.22, 95% CI 0.14 to 0.36), although the trial’s primary outcomes of infant weight and height did not differ between groups,^21^ while similar task-shared approaches have improved mother-infant interaction across low- and middle-income countries.^22^ These findings provide a rationale for considering contextually adapted, community-based approaches in Bangladesh. Finally, longitudinal studies incorporating independent assessments of child behaviour are needed to clarify the temporal relationship between maternal symptoms and children’s socio-emotional development, and to investigate the pathways through which these associations may arise.

### Conclusion

In Bangladesh, children of mothers with high anxiety or depression symptoms were more often reported as sad or aggressive and more often experienced violent discipline, particularly severe physical punishment. The lower likelihood of being developmentally on track seen before adjustment was largely accounted for by socioeconomic and family characteristics, and the adjusted estimate was too imprecise to confirm or exclude a remaining association. Maternal mental health should be considered in parenting and early childhood programmes, and longitudinal studies with independent assessment of children are needed to establish the direction of these associations.

## Data Availability

The Bangladesh MICS 2025 datasets are publicly available from the UNICEF MICS website (https://mics.unicef.org) after registration and approval of a research request; the authors are not permitted to redistribute them. The Stata code used for the analysis is available from the corresponding author on reasonable request.

https://mics.unicef.org/surveys

## Supplementary tables

**Table S1.** Washington Group classification of anxiety and depression symptoms, by frequency and intensity.

| **Frequency of the feeling** | **Intensity: a little** | **Intensity: between a little and a lot** | **Intensity: a lot** |
|---|---|---|---|
| Daily | Level 2 | Level 3 | Level 4 |
| Weekly | Level 2 | Level 2 | Level 3 |
| Monthly | Level 2 | Level 2 | Level 2 |
| A few times a year | Level 1 | Level 1 | Level 1 |
| Never | Level 1 | Level 1 | Level 1 |

The same classification is applied separately to anxiety (feeling worried, nervous or anxious) and to depression, exactly as specified in the Washington Group analytic guidelines for the Short Set on Functioning-Enhanced.<sup>15</sup> Respondents who answered “never” were not asked about intensity. Level 4 is the cut-off the Washington Group uses to identify disability in these domains. In this study, high symptoms were defined as level 3 or 4 on either domain; each mother was assigned the higher of her anxiety and depression levels.

**Table S2.** Anxiety and depression as separate exposures, all outcomes (adjusted OR, 95% CI)

| **Outcome** | **Anxiety level 3-4** | **Depression level 3-4** | **Either level 3-4 (primary exposure)** | **Either level 4 (WG cut-off)** |
|---|---|---|---|---|
| ECDI2030 on track | 0.88 (0.71-1.08) | 0.84 (0.68-1.03) | 0.91 (0.76-1.09) | 0.89 (0.66-1.20) |
| Sad or depressed daily/weekly | 2.07 (1.48-2.89) | 3.57 (2.54-5.02) | 2.54 (1.88-3.44) | 2.86 (1.81-4.52) |
| Aggression more than peers | 1.64 (1.30-2.07) | 1.89 (1.47-2.43) | 1.70 (1.37-2.10) | 1.79 (1.28-2.50) |
| Any violent discipline | 1.34 (0.95-1.88) | 1.36 (0.93-1.97) | 1.39 (1.02-1.89) | 1.40 (0.86-2.30) |
| Psychological aggression | 1.43 (1.06-1.93) | 1.66 (1.18-2.33) | 1.50 (1.15-1.97) | 1.52 (0.99-2.32) |
| Any physical punishment | 1.24 (0.99-1.53) | 1.36 (1.07-1.72) | 1.30 (1.08-1.57) | 1.47 (1.09-1.99) |
| Severe physical punishment | 1.42 (1.16-1.73) | 1.54 (1.23-1.92) | 1.48 (1.23-1.77) | 1.76 (1.31-2.35) |

**Table S3.**
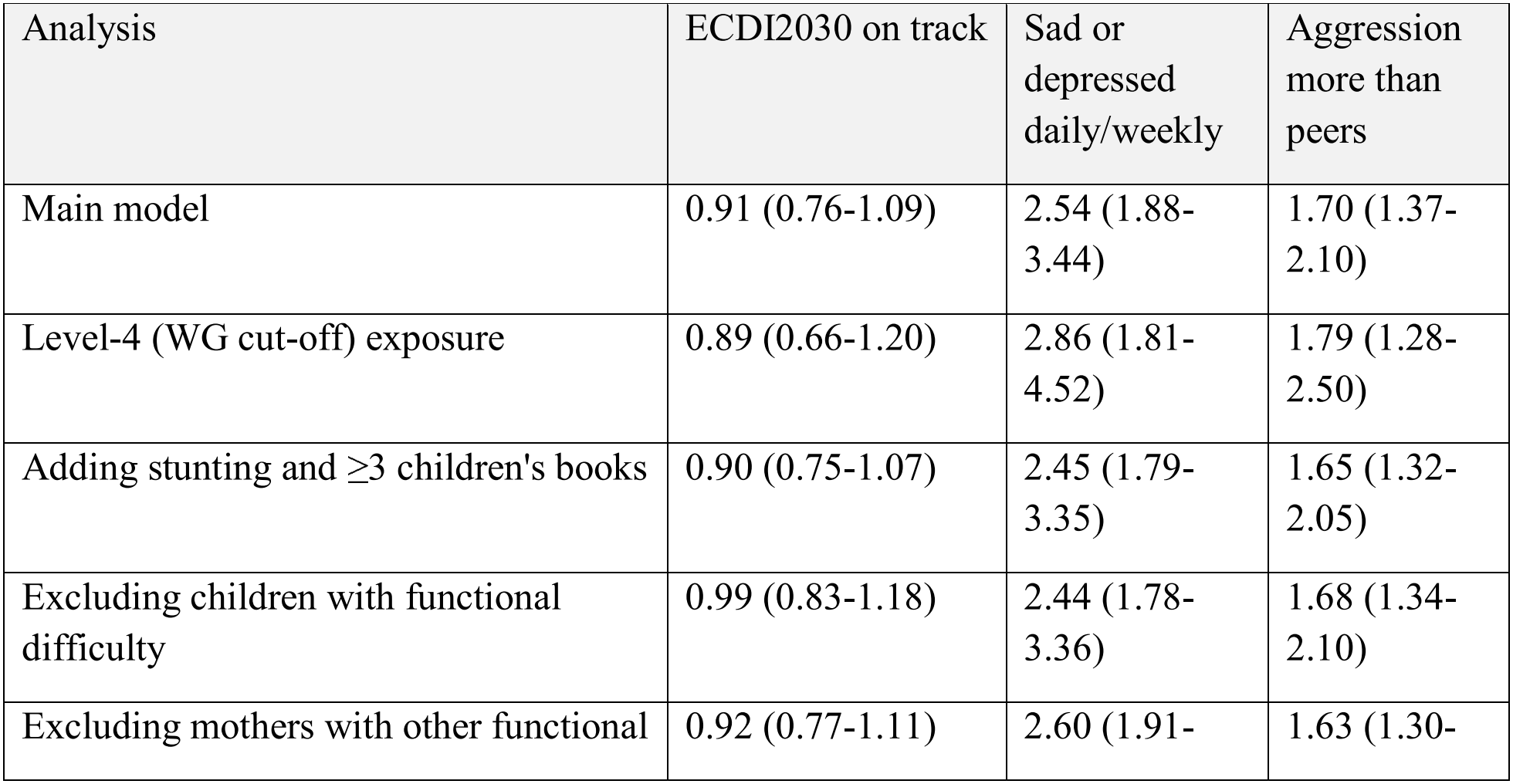
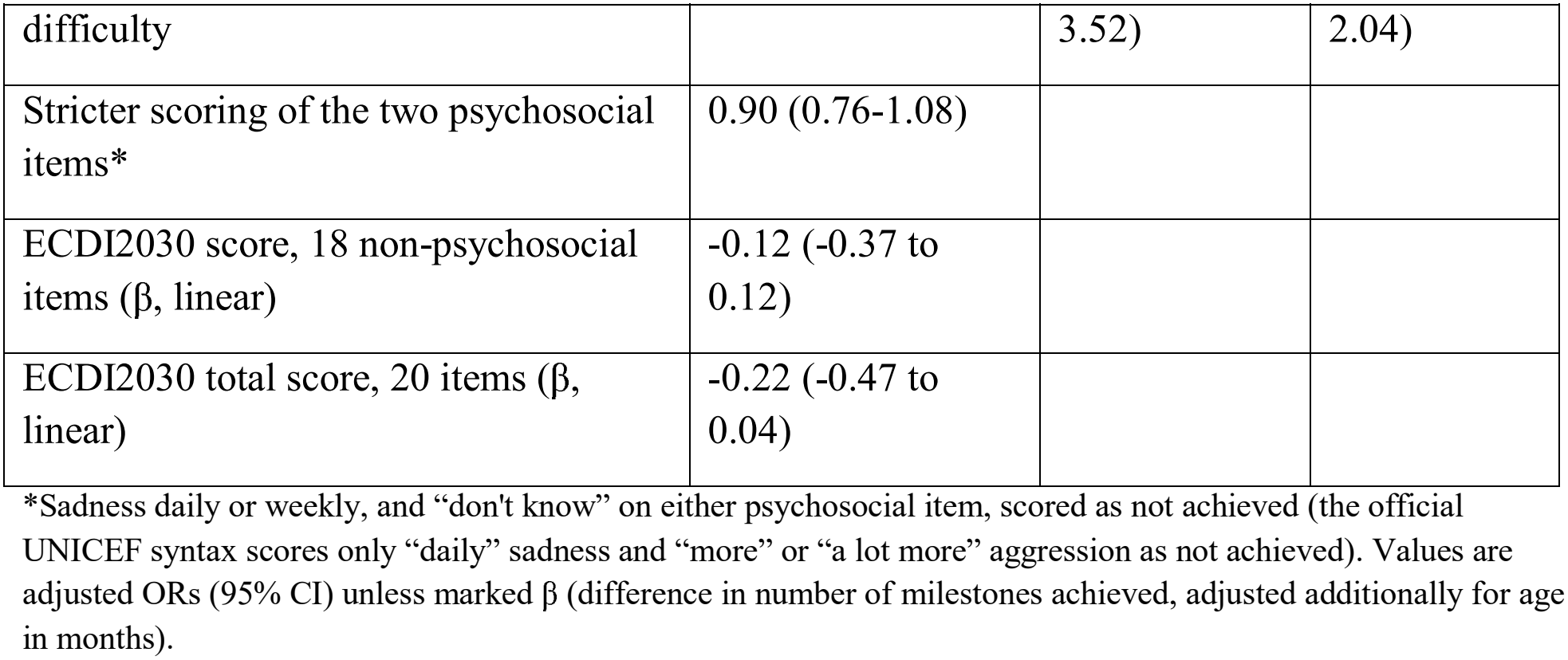
Sensitivity analyses (high vs low symptoms)

| Analysis | ECDI2030 on track | Sad or depressed daily/weekly | Aggression more than peers |
|---|---|---|---|
| Main model | 0.91 (0.76-1.09) | 2.54 (1.88-3.44) | 1.70 (1.37-2.10) |
| Level-4 (WG cut-off) exposure | 0.89 (0.66-1.20) | 2.86 (1.81-4.52) | 1.79 (1.28-2.50) |
| Adding stunting and ≥3 children's books | 0.90 (0.75-1.07) | 2.45 (1.79-3.35) | 1.65 (1.32-2.05) |
| Excluding children with functional difficulty | 0.99 (0.83-1.18) | 2.44 (1.78-3.36) | 1.68 (1.34-2.10) |
| Excluding mothers with other functional difficulty | 0.92 (0.77-1.11) | 2.60 (1.91-3.52) | 1.63 (1.30-2.04) |
| Stricter scoring of the two psychosocial items* | 0.90 (0.76-1.08) |  |  |
| ECDI2030 score, 18 non-psychosocial items (β, linear) | -0.12 (-0.37 to 0.12) |  |  |
| ECDI2030 total score, 20 items (β, linear) | -0.22 (-0.47 to 0.04) |  |  |

\*Sadness daily or weekly, and “don't know” on either psychosocial item, scored as not achieved (the official UNICEF syntax scores only “daily” sadness and “more” or “a lot more” aggression as not achieved). Values are adjusted ORs (95% CI) unless marked β (difference in number of milestones achieved, adjusted additionally for age in months).

**Table S4.** Effect modification of the association with ECDI2030 on-track status.

| Modifier | Ratio of ORs (95% CI) | P for interaction |
|---|---|---|
| Female child | 1.08 (0.76-1.54) | 0.67 |
| Poorest two wealth quintiles | 0.95 (0.67-1.33) | 0.75 |

**Table S5.** Full adjusted model for ECDI2030 on-track status.

| Variable | aOR (95% CI) | P |
|---|---|---|
| Maternal symptoms: level 2 (ref level 1) | 0.91 (0.82-1.02) | 0.107 |
| Maternal symptoms: level 3-4 (ref level 1) | 0.89 (0.74-1.06) | 0.194 |
| Child age 36-47 m (ref 24-35) | 0.41 (0.36-0.46) | <0.001 |
| Child age 48-59 m (ref 24-35) | 0.19 (0.16-0.22) | <0.001 |
| Female child | 1.35 (1.23-1.49) | <0.001 |
| Maternal age 18-24 (ref 25-34) | 0.97 (0.86-1.10) | 0.619 |
| Maternal age 35-49 (ref 25-34) | 1.06 (0.92-1.22) | 0.441 |
| Maternal education lower secondary/secondary (ref none/primary) | 1.38 (1.23-1.55) | <0.001 |
| Maternal education higher secondary+ (ref none/primary) | 1.81 (1.54-2.13) | <0.001 |
| Wealth: second (ref poorest) | 1.16 (1.02-1.32) | 0.025 |
| Wealth: middle | 1.27 (1.10-1.46) | 0.001 |
| Wealth: fourth | 1.62 (1.38-1.89) | <0.001 |
| Wealth: richest | 1.82 (1.51-2.19) | <0.001 |
| Urban | 1.07 (0.95-1.21) | 0.251 |
| Division: Barishal (ref Dhaka) | 0.75 (0.62-0.91) | 0.004 |
| Division: Chattogram | 0.88 (0.76-1.02) | 0.094 |
| Division: Khulna | 0.90 (0.76-1.06) | 0.205 |
| Division: Mymensingh | 0.97 (0.79-1.20) | 0.806 |
| Division: Rajshahi | 1.20 (1.00-1.43) | 0.052 |
| Division: Rangpur | 0.64 (0.54-0.75) | <0.001 |
| Division: Sylhet | 0.81 (0.68-0.98) | 0.031 |
| Muslim household | 1.00 (0.83-1.21) | 0.978 |
| Two or more under-five children | 0.94 (0.84-1.06) | 0.316 |
| Father lives in household | 1.20 (1.04-1.39) | 0.012 |
| Mother other functional difficulty | 0.73 (0.50-1.07) | 0.104 |
| Children ever born (per child) | 0.90 (0.85-0.96) | <0.001 |

n = 13,572. The steep fall in on-track odds with age reflects the ECDI2030's age-specific thresholds.

**Table S6.** Exploratory decomposition of the association between high maternal symptoms and child socio-emotional difficulties by violent discipline. Severe physical punishment explained about one tenth of the higher aggression among children of mothers with high symptoms.

| Outcome | Mediator | Total effect, pp | Direct effect, pp | Indirect effect, pp (95% CI) | Proportion mediated, % (95% CI) |
|---|---|---|---|---|---|
| Aggression more than peers | Severe physical punishment | 6.25 | 5.58 | 0.67 (0.28 to 0.99) | 10.7 (4.3 to 21.4) |
| Aggression more than peers | Any violent discipline | 6.25 | 6.03 | 0.22 (0.01 to 0.44) | 3.6 (0.3 to 7.8) |
| Sad or depressed daily/weekly | Severe physical punishment | 5.85 | 5.62 | 0.23 (0.07 to 0.46) | 4.0 (1.3 to 7.6) |
| Sad or depressed daily/weekly | Any violent discipline | 5.85 | 5.92 | −0.06 (−0.19 to 0.02) | −1.0 (−3.2 to 0.3) |

pp = percentage points. Effects are adjusted average marginal risk differences (high vs low symptoms) from survey-weighted logistic models with the covariates in Table 3. Total effect = model without the mediator; direct effect = model adding the mediator; indirect effect = difference (difference method). 95% CIs from 200 bootstrap replicates resampling clusters within strata. Mediation was not estimated for ECDI2030 on-track status because the adjusted total association was compatible with no difference (risk difference -1.7 pp, SE 1.7). Cross-sectional data: mediation estimates describe statistical decomposition, not established causal pathways.

## Acknowledgements

The authors thank the Bangladesh Bureau of Statistics and UNICEF Bangladesh for conducting the Bangladesh Multiple Indicator Cluster Survey 2025, and the UNICEF MICS programme for making the data available. icddr,b acknowledges with gratitude the commitment of the Governments of Bangladesh and Canada to its research efforts, as well as its core donors for their unrestricted support.

## Financial support

The authors have not received any funding for this research.

## Conflict of interest

The authors declared no potential conflict of interests. All authors confirmed that there is no professional affiliation, financial agreement, or other involvement with any company whose product figures prominently in the submitted paper.

## Author contributions

Conceptualization: MKH

Methodology: MKH, MAR

Data analysis and interpretation: MKH, MAR

Writing draft: MKH, MSJ, SMQ

Writing review and editing: MSJ, MAR, TA, HS

Guarantor: MKH

All authors have read and approved the content presented in the manuscript.

## Patient consent for publication

Not applicable.

## Patient and Public Involvement

Patients or the public were not involved in the design, or conduct, or reporting, or dissemination plans of our research.

## Ethics approval and consent to participate

This study was a secondary analysis of anonymised data from the Bangladesh MICS 2025, obtained from the UNICEF MICS programme; no identifiable information was available to the authors. Informed consent was obtained by the survey teams from all adult respondents, and consent from a parent or caretaker plus assent were obtained for respondents younger than 18 years.

## Declaration of AI usage

Claude (Anthropic) was used to assist in language editing, clarity enhancement, and formatting of this manuscript. The authors reviewed, verified, and approved all content to ensure accuracy and integrity. No AI tool was used for data analysis, interpretation, or the generation of scientific findings.

## Notes

### Competing Interest Statement

The authors have declared no competing interest.

